# Exposure pathways to fecal contamination for mothers and neonates in rural public healthcare facilities

**DOI:** 10.64898/2026.12.22.26371218

**Authors:** Joyce Kisiangani, Katie Connors, Blastus Bwire, Mwanzia Kioko, Jeremy Lowe, Yoshika S. Crider, Amy J. Pickering

## Abstract

Healthcare associated infections (HAIs) among neonates are a major burden in Sub-Saharan Africa (SSA). In Kenya, over 88% of women report giving birth in healthcare facilities, potentially exposing mothers and their neonates to HAIs. We identified potential environmental exposure pathways to fecal contamination for mothers and their neonates in rural healthcare facilities and facility-level risk factors for fecal exposure and infection risk in maternity wards.

We conducted a cross-sectional study to identify rural public healthcare facilities with 30 or more births per month in Western Kenya and implemented structured surveys with healthcare facility staff to evaluate facility infrastructure, infection prevention and control (IPC) practices and challenges, and maternity unit characteristics. To assess the prevalence of environmental contamination, we collected two water samples, one staff hand rinse sample, and two surface swab samples from the maternity wards of each facility. *E. coli* was quantified using IDEXX Colilert-18 assays, and cefotaxime-resistant *E. coli* isolated by subculturing a subset of positive wells in cefotaxime-spiked Colilert-18 assays. We applied unadjusted log-binomial regression models to estimate associations between each facility-level characteristic and fecal contamination across water, hands, and surfaces.

We enrolled 60 facilities with a median of 40 live births per month. *E. coli* was detected in 60% of water samples, in 9% of healthcare provider hand rinses, and on 6% of surfaces in maternity wards. Of the 48 water and 3 surface swab samples that were positive for *E. coli* and subcultured for antibiotic-resistant bacteria, 21% and 67% were positive for cefotaxime-resistant *E. coli*. The median IPC budget was US$77.50 per month among the 78% of facilities reporting an IPC budget. The main challenges reported by staff related to IPC implementation were disinfectant and hand-hygiene supply shortages (45% and 55%), which had median monthly expenditures of US$29.10 and US$19.40, and insufficient water treatment (42%). Forty-five percent of facilities fetched water in storage containers from outdoor taps connected to water tanks and transported the containers into the delivery room. The 38 facilities with combined ground level and elevated tanks refilled them a median of every 6 days (IQR: 0.25-22.5 days). Fecal contamination in maternity ward water supply was inversely associated with having an onsite water source (borewell) (PR = 0.73, 95% CI: 0.48–1.02), a dedicated IPC budget (PR = 0.67, 95% CI: 0.55–0.82), and providing vaginal deliveries only (PR = 0.64, 95% CI: 0.35–0.96). Larger facilities serving ≥1,500 patients/month had a 76% lower prevalence of *E. coli* contamination on surfaces compared with smaller facilities (PR = 0.24, 95% CI: 0.04–1.00).

We observed fecal contamination in water, surfaces, and hands of healthcare providers in maternity wards. Mother and neonate fecal exposure may be influenced by water source, allocated budget for IPC activities, and facility size, potentially due to smaller facilities lacking resources and staff for IPC. Facilities face challenges implementing IPC and have multiple environmental pathways, especially water supply, that expose mothers and neonates to fecal contamination.

## Introduction

More than half of the 36 million annual births in sub-Saharan Africa (SSA) occur in healthcare facilities [1]. In Kenya, over 88% of women report giving birth in a healthcare facility [2]. However, most of these facilities have inadequate water, sanitation, and hygiene and could place mothers and their neonates at risk of healthcare-associated infections (HAIs), including sepsis [3,4]. Estimates suggest that HAIs may be responsible for up to 42% of deaths in the neonatal period among infants born in healthcare settings in SSA [3].

Neonatal sepsis can be caused by postnatal horizontal transmission [3,5,6]. In a hospital-based cohort study, Styczynski et al [6] found rectal colonization with Extended-Spectrum Beta-Lactamase producing bacteria (ESBL-PB) and Carbapenem-Resistant Bacteria (CRB) in 89% and 72% of newborns. Among 177 women, rectal colonization with ESBL-PB and CRB increased from 77% to 98% and 15% to 89% of women post-delivery, suggesting exposure to a contaminated hospital environment [6]. These findings highlight the potential for healthcare-associated transmission of antibiotic-resistant (ABR) Gram-negative bacteria (GNB), including *Escherichia coli* (*E. coli*), one of the major GNB associated with neonatal sepsis. Hospital-based data estimate that *E. coli* accounts for approximately 10% of neonatal sepsis in SSA [1]. Although *E. coli* is one of the ESKAPEE pathogens, a group of priority pathogens resistant to multiple classes of antibiotics and associated with HAIs globally and in Kenya [1,7], it receives relatively little public health attention despite its contribution to hospital-acquired neonatal infections in SSA [1,7].

Studies evaluating hospital environmental contamination in SSA have primarily focused on bacterial contamination or ABR among isolates recovered from high-touch environmental surfaces and medical equipment [6,8–12]. These studies report high contamination levels, with bacteria detected on up to 95.9% of sampled surfaces and ESBL-PB identified on 4%–77% of surfaces across LMICs [6,10,11,13]. In contrast, comparatively little evidence exists on bacterial contamination and ABR in other healthcare environmental reservoirs, particularly healthcare facility water supplies and staff hands. A World Health Organization (WHO) report published in 2023 highlighted that few countries have national data on healthcare facility water quality, although available evidence indicates that facility water supplies may be microbiologically contaminated [4,14]. Likewise, a recent systematic review found that *E. coli* was frequently detected on hands in community settings, while a hospital-based study in Tanzania reported contamination on 18.5% of maternal hand swabs with third-generation cephalosporin-resistant GNB, highlighting the potential role of hands in bacterial pathogen transmission to neonates [15,16]. However, few studies have simultaneously evaluated multiple healthcare environmental reservoirs to identify potential bacterial exposure pathways for mothers and neonates.

The aim of this study was to identify potential exposure pathways for mothers and neonates to fecal contamination in rural remote healthcare facilities in Kenya. This will provide information as to how fecal contamination is transmitted through environmental pathways in the maternity ward. This study also identified facility-level characteristics associated with increased risk to fecal exposure from water, healthcare provider hands, and high touch surface areas in the rural healthcare facilities.

## Materials and Methods

### Facility enrollment

This cross-sectional study was conducted in 60 rural health care facilities. The sampling frame constituted public healthcare facilities in western Kenya that met the following eligibility criteria: 1) had 30 or more births per month, 2) had unchlorinated water supply, and 3) located within Kisumu, Busia, Migori, and Siaya counties, where our collaborating NGO, CARE-Kenya, had ongoing programming. We conducted structured surveys with healthcare facility staff with relevant expertise in infection prevention and control (IPC), water and energy infrastructure and services, and maternity unit characteristics across the 60 healthcare facilities. Additionally, we conducted environmental sampling to determine environmental contamination within the same facilities.

### Environmental sampling

Environmental samples from water, hand rinse, and surfaces were collected within the maternity wards of the 60 health care facilities. Each water sample was collected in a 500mL Whirl-Pak bag (Whirl-Pak^®^, Nasco Sampling, Fort Atkinson, WI, USA) from a drinking water storage container and the water supply in the maternity ward. Hand rinse samples were collected from a health care staff working in the maternity ward. A healthcare staff fully submerged their left hand in a large zip lock type–bag pre–filled with 500 mL bottled water. A technician massaged the left hand from the outside of the bag for 15 seconds, making sure to massage each finger, between the finger, and the palm. With the left hand still fully submerged in the bag, the technician shook the bag horizontally for 15 seconds before removing the staff’s left hand from the bag. The same process was repeated in the same bag with the right hand. Swabs in neutralizing buffer (NB) (Puritan ESK sampling kit, Guilford, ME, USA) were used to sample the maternity ward sink drain and a patient bed rail in the maternity ward in each facility. For each surface type, one swab was used. A sterile square plastic stencil measuring 100 cm^2^ was used to define the swabbed area for the sink drain, while the same surface area was approximated for the bed rail. Water, hand rinse, and surface swab samples were shipped at 4ᵒC to the testing laboratory and processed immediately upon arrival.

### Detection and enumeration of *<u>Escherichia coli</u>* and cefotaxime-resistant *<u>Escherichia coli</u>*

*E. coli* was enumerated using IDEXX Colilert-18 media. Colilert-18 media was added to 100mL of each water sample type and each hand rinse sample, then poured into an IDEXX Quanti-Tray and incubated aerobically at 35ᵒC for 24 hours. For the surface swab sample, the buffer solution containing the swab was vortexed for 30 seconds and 10mL of the solution was added into a Whirl-Pak bag containing 90mL of bottled water. Colilert-18 media was added to the 100mL of each surface swab sample dilution, poured into an IDEXX Quanti-Tray, and incubated aerobically at 35ᵒC for 24 hours. For each facility, the Quanti-Tray with the highest most-probable-number (MPN/ mL or MPN/ cm^2^) for *E. coli* was sterilized at the back with ethanol, and a micropipette was used to poke a hole at the back of the Quanti-Tray and transfer 100 µL sample into a Whirl-Pak bag prepared with 100mL of bottled water. 80µL of cefotaxime solution (concentration of 5 mg/mL) was added to the 100mL Whirl-Pak bag, mixed, poured into an IDEXX Quanti-Tray, and incubated aerobically at 35ᵒC for 24 hours. For quality assurance and control, one laboratory blank (bottled water) was run per day. Quanti-Trays were counted immediately after removing them from the incubator using a comparator tray as the reference. Wells that were yellow were marked as total coliform. Wells that were yellow and fluorescent were marked and counted as positive for *E. coli*. Wells that were yellow and fluorescent from trays with cefotaxime added were marked and counted as positive for cefotaxime-resistant *E. coli*.

### Onsite detection of free chlorine residue

Free chlorine residual (FCR) and total chlorine measurements were taken from a water tap closest to the maternity ward or a tap supplying water to the maternity ward, at each facility, using the N, N-diethyl-p-phenylenediamine (DPD) method with a HACH DR300 chlorine meter. An FCR test of stored drinking water was conducted among facilities that reported treating stored drinking water.

### Statistical Analysis

Data were captured using SurveyCTO and exported to Microsoft Excel. All statistical analyses were performed using R statistical software (version 2026.01.2+418; Posit Software, PBC, Boston, MA, USA). Descriptive statistics for maternal and neonatal service characteristics, IPC, water infrastructure and energy, and environmental contamination were reported as percentages for categorical variables and measures of central tendency for continuous variables. To estimate associations, we applied log-binomial regression models (family = binomial, link = log) to estimate prevalence ratios (PRs) and 95% confidence intervals (95% CIs) for association between each facility-level characteristic and fecal contamination (presence or absence of *E. coli*) in water, hand rinse, and surface samples [17]. Univariable log-binomial regression analyses were performed only for exposures with an overall *E. coli* prevalence of at least 5%.

### Ethics Statement

We conducted fieldwork from 15 November 2023 to 22 December 2023. We obtained ethical approval from the University of California, Berkeley (CPHS protocol number: 2022-05-15348) and Maseno University Scientific and Ethics Review Committee (Ref: MSU/DRPI/MUSECRC/01236/23); and obtained a research permit from the National Commission for Science, Technology and Innovation (license number NACOSTI/P/23/28437). All participants provided written consent for participation.

## Results

The surveyed facilities were classified as either county referral hospitals (2), sub-county hospitals (35), health centers (21), or dispensaries (2) (Fig 2). A total of 60 facilities with a median of 1,500 patients (IQR 800–2125) and 40 live births (IQR 30-65) per month were surveyed. There were few routine cesarean sections (median 0, IQR 0-0) per month, with 67% of below median size (level 2 and 3) and 75% of above median size (level 4 and 5) facilities reporting at least one cesarean delivery in the previous month. The reported median monthly maternal and neonatal infections was 1 for both mothers and their neonates (IQR 0-2) and (IQR 0-3). Women typically stayed for 24 hours post-delivery (IQR 24-24).

### Infection prevention and control

Facilities had guidelines for waste management (100%), standard IPC precaution (97%), disinfection and sterilization (97%), and hand hygiene (97%). There were also guidelines available for healthcare worker protection (77%), prevention of HAIs (70%), and antibiotic stewardship (65%), and almost all facilities had trained their staff on IPC precautions (97%). Only 30% formally collected data on HAIs. The majority (85%) had a functioning microbiology laboratory, but only 30% of these had onsite antimicrobial susceptibility testing (AST) capacity (Table 1).

**Table 1.** Facility-based characteristics related to infection prevention and control (IPC) and water infrastructure and energy, western Kenya, 2023 (N = 60).

| Facility based characteristic | n (%) – Yes |
|---|---|
| Does this facility have guidelines available for: |  |
| Waste management | 60 (100%) |
| Standard IPC precaution | 58 (97%) |
| Disinfection and sterilization | 58 (97%) |
| Hand hygiene | 58 (97%) |
| Health care worker protection and safety | 46 (77%) |
| Prevention of hospital-acquired infections | 42 (70%) |
| Antibiotic stewardship | 39 (65%) |
| Have facility staff received training on IPC precautions? | 58 (97%) |
| Does this facility have access to a functional microbiological laboratory (on or off healthcare facility)? | 51 (85%) |
| Specifically, does this laboratory conduct antibiotic susceptibility tests (AST) (i.e., antibiograms)? | 18/51 (35%) |
| Does this facility have a budget allocated specifically for IPC? | 47 (78%) |
| In the last 6 months, have any supply limitations of disinfectant limited your ability to disinfect surfaces and equipment? (This can include running out or rationing supplies). | 27 (45%) |
| In the last 6 months, have any supply limitations of hand hygiene products limited your ability to practice hand hygiene as you would like? (This can include running out or rationing supplies). | 33 (55%) |
| Has it ever become so crowded that there is more than 1 patient per bed? | 13 (22%) |
| Do family members ever stay overnight at the facility with patients as caregivers? | 51 (85%) |
| Does this facility collect data on number of hospital-acquired infections (HAIs)? | 18 (30%) |
| Does this healthcare facility pay for water? This includes payment any time during the year. | 23 (38%) |
| In the last 3 months, have you faced any shortages in water supply at this facility? | 19 (32%) |
| How many functional indoor taps are used to access water at this healthcare facility? | 41 (68%) |
| Does this facility do anything to the drinking water to make it safer or cleaner before you drink it? | 35 (58%) |
| In the past 1 month, has this facility done any water quality testing? | 2 (3%) |
| In the last 30 days, has your electricity supply ever limited your ability to power equipment at this facility? | 40 (67%) |
| Did this facility previously report water treatment with chlorine (e.g., WaterGuard, Aquaguard) for drinking water? | 31 (52%) |
| Facilities with detectable free chlorine (>= 0.1 mg/L) in stored drinking water among facilities reporting chlorine water treatment | 3/31 (10%) |
| Facilities with detectable chlorine residual (>= 0.1 mg/L) in the tap closest to maternity ward or the tap supplying water to the maternity ward |  |
| Detectable total chlorine residual | 5 (8%) |
| Detectable free chlorine residual | 2 (3%) |

Items are presented as worded in the facility survey.

The median IPC budget was US$77.5 per month among facilities (78%) with an IPC budget (Fig 1). The main challenges related to IPC implementation included disinfectant/sterilization (45%) and hand hygiene supply shortages (55%), which had median monthly expenditures of US$29.1 and US$19.4, respectively (Fig 1). Among those with an IPC budget, only 30% reported limited water supply, 49% reported disinfectant/ sterilization shortages, and 53% reported hand hygiene shortages. Among facilities that relied on sodium hypochlorite for surface disinfection (97%), the median volume of disinfectant used was 20 L per month (IQR 15-40), equivalent to approximately 0.67 L per facility per day. Only 38% of facilities reported paying a monthly water supply bill; among these the median monthly water supply bill expenditure was US$77.5 (Fig 1). Other challenges related to IPC implementation included caregivers staying overnight at the facility (85%), overcrowding (two or more patients in a bed) (22%), and limited water supply (32%).

**Figure 1.**
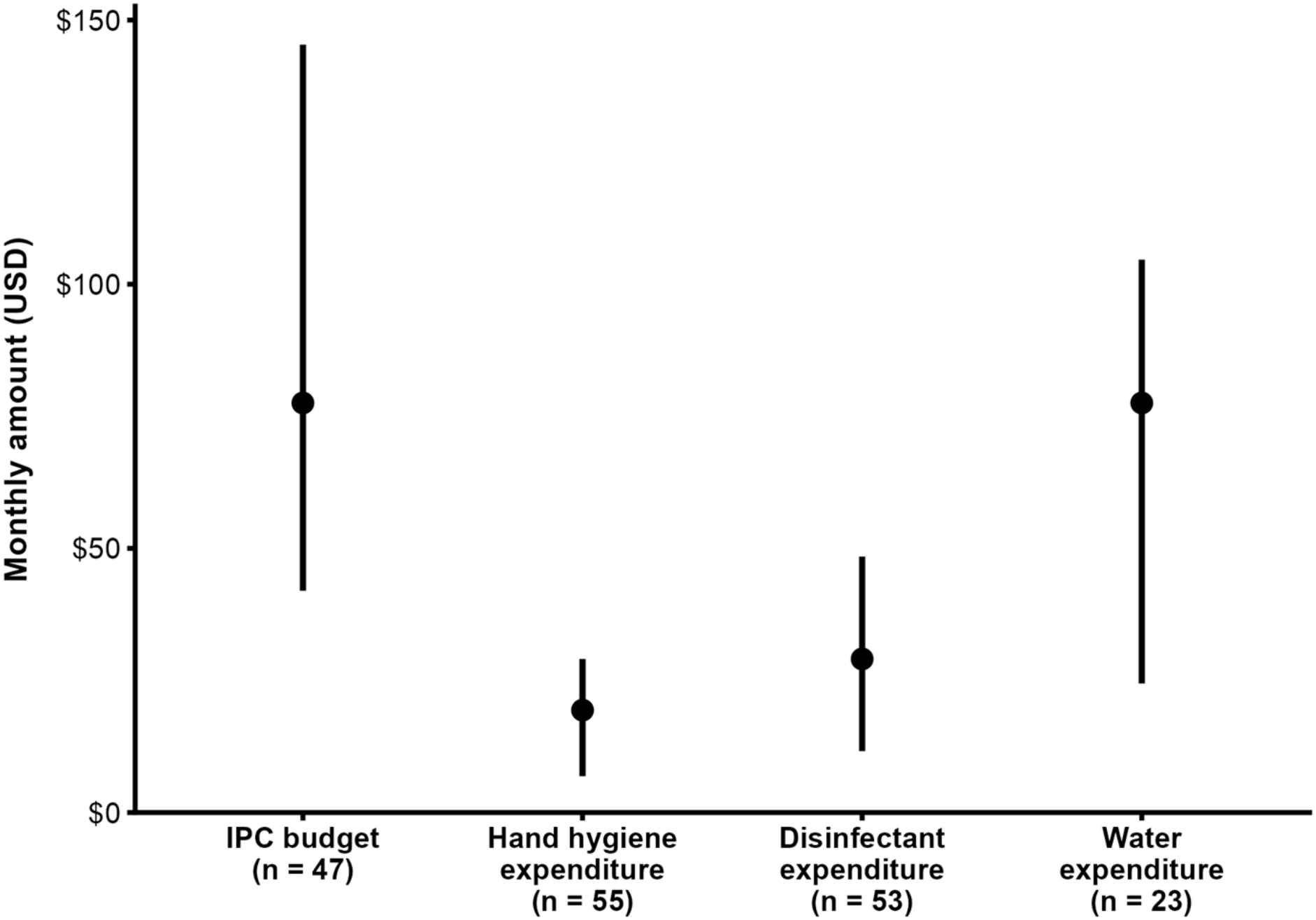
Monthly IPC budgets and related expenditures per facility. Medians and interquartile ranges are shown. IPC budgets include only facilities reporting an IPC budget (n=47/60); expenditure categories include facilities with available data for each item. Values were converted from Kenyan Shillings to U.S. dollars (129 KES/USD; Google, December 18, 2025).

Just over half (58%) of the facilities reported conducting some form of drinking water treatment. Among these, 69% reported chlorination (liquid, solid tablet, or powder), 14% filtration, 14% chlorination and/ or boiling, and 3% reported chlorination and/ or filtration. Of the 31 facilities that treated their stored drinking water, 90% had no detectable free chlorine residual (<0.1 mg/L) in a stored water sample, suggesting ineffective water treatment. Only 3% of the facilities reported conducting any form of water quality testing.

### Water infrastructure and energy

The main source of water for facilities was utility supply (piped into the facility) (38%), borewell (38%), rainwater (22%), or local vendors (2%) (Fig 2). Among facilities that primarily rely on utility supply, onsite borewells, and rainwater, 74%, 65% and 31% were larger size facilities (level 4 or 5), respectively (Fig 2). The single facility that relied on water vendors was also a larger-size facility. Correspondingly, 46% of larger facilities primarily relied on utility supply, compared to 26% of smaller facilities (Fig 2). More than half of facilities (68%) had both indoor and outdoor water taps.

**Figure 2.**
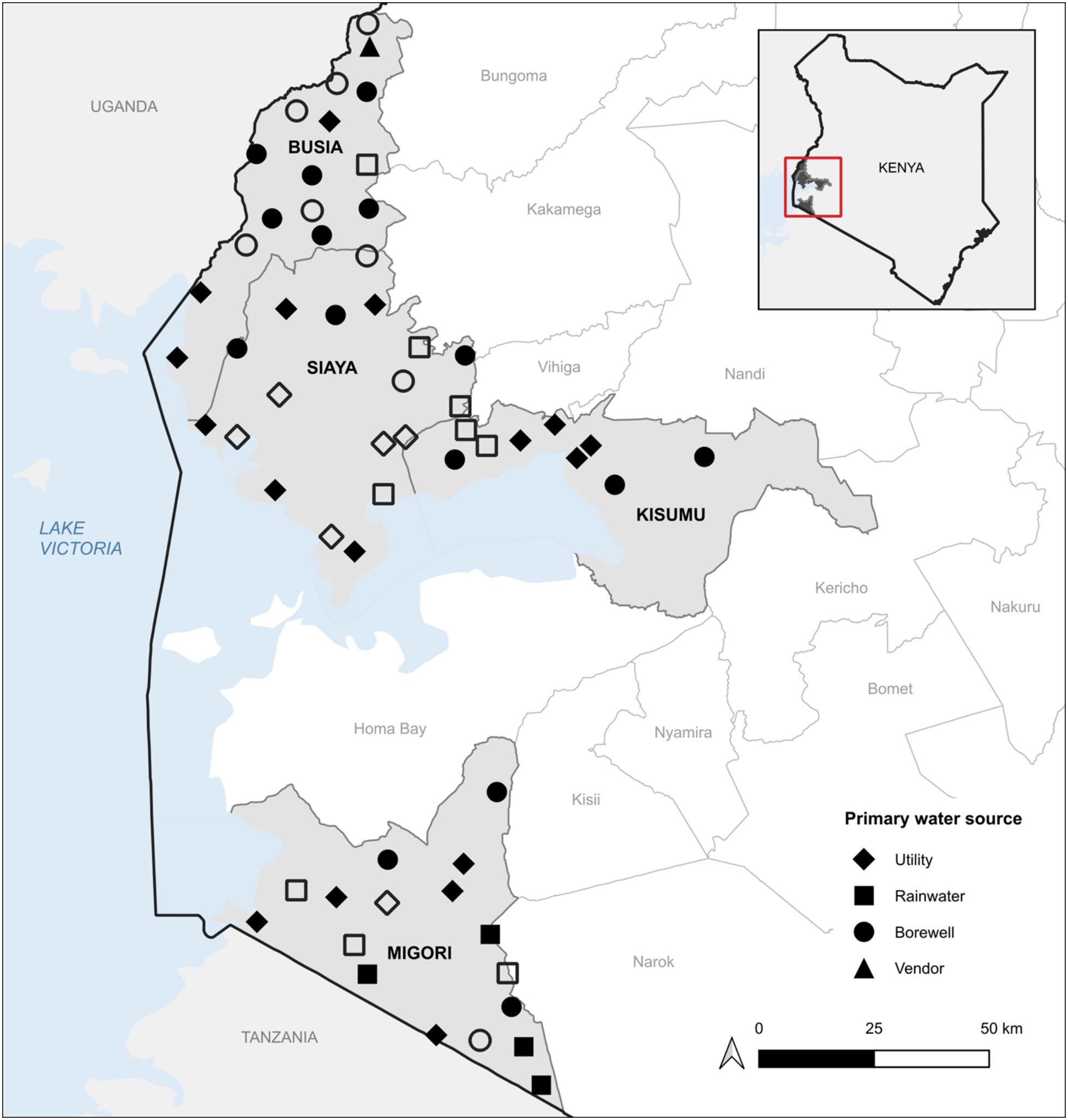
Location of the HCFs across Busia, Siaya, Kisumu, and Migori counties. Filled symbols indicate larger facilities serving a median ≥1,500 patients/month (level 4/5: sub-county and county referral hospitals); open symbols indicate smaller facilities serving a median <1,500 patients/month (level 2/3: dispensaries/health centers). Symbol shape denotes the facility’s primary water source. County boundaries: IEBC via HDX; lakes and country boundaries: Natural Earth.

To supply water into the delivery room, 45% of facilities had to fetch water in storage containers from outdoor water taps (e.g., a ground-level water storage tank or a standpipe) and transport the containers into the delivery room. Among facilities using this water conveyance method, 81% had *E. coli* contamination in their water samples. In 37% of facilities, water was collected directly from an indoor tap in the delivery room. Among facilities with an indoor tap, 64% had *E. coli* contamination in their water samples. Other facilities (18%) relied on a mix of methods to supply water into the delivery room. For example, 7% fetched water in containers from outdoor taps and collected water directly from an indoor tap, 5% had water storage tanks placed in the delivery room ceiling and additionally fetched and transported water in storage containers from an outdoor tap or an indoor tap located in another room into the delivery room. Only 8% and 3% of taps closest to the maternity or that supplied water to the maternity had detectable total and free chlorine residue (>=0.1 mg/L).

There was a median of 4 outdoor water storage tanks (IQR: 3-6 tanks); 3 ground level water storage tank (IQR: 2-4 tanks) and 1 elevated water storage tank (IQR: 0-2 tanks) per facility. The 38 facilities with combined ground level and elevated tanks refilled them a median of every 6 days (IQR: 0.25-22.5 days), while 54 facilities with ground level tanks only and 42 facilities with elevated tanks only refilled them at a median of every other day (IQR: 0-5 days) and every 2.5 days (median = 2.5, IQR: 0-10.75 days). Facilities with combined ground-level and elevated storage tanks had the longest median refill interval when supplied primarily by rainwater (17 days; IQR: 5–272), followed by utility water (8.5 days; IQR: 1.25–17.2), whereas borehole-supplied facilities had the shortest refill interval (1.5 days; IQR: 0–7.75). The combined storage capacity of the largest ground-level and the largest elevated water tanks across 38 facilities had a median volume of 15,000 L (IQR: 13,500–30,000 L). More than half of the facilities (67%) reported limited grid electricity, which could interfere with water supply (where facilities pump water using grid electricity into water storage tanks before usage).

### Environmental contamination

We collected 294 environmental samples which represented 59 facilities (118 water), 58 facilities (58 hand rinse), and 59 facilities (118 surface swabs) (Table 2). Surface swab samples from the maternity wards were from the recovery rooms (57), delivery rooms (56), and standard patient rooms (5), and hand rinse samples were from nurses (55) and facility staff working in the maternity ward (3).

**Table 2.**
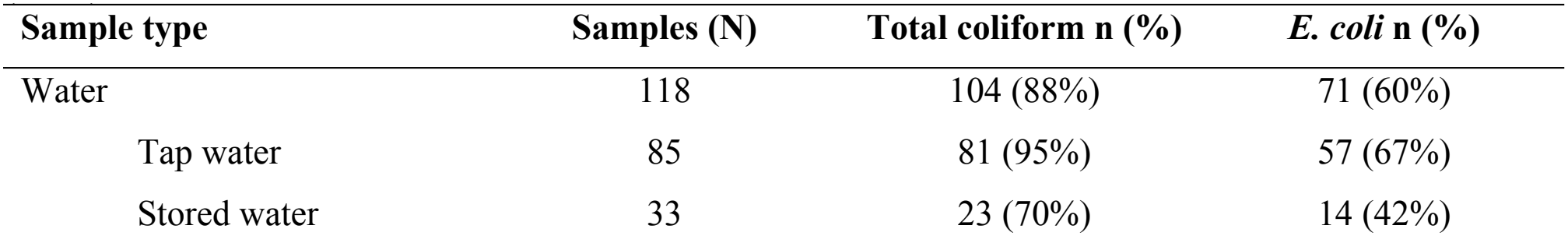
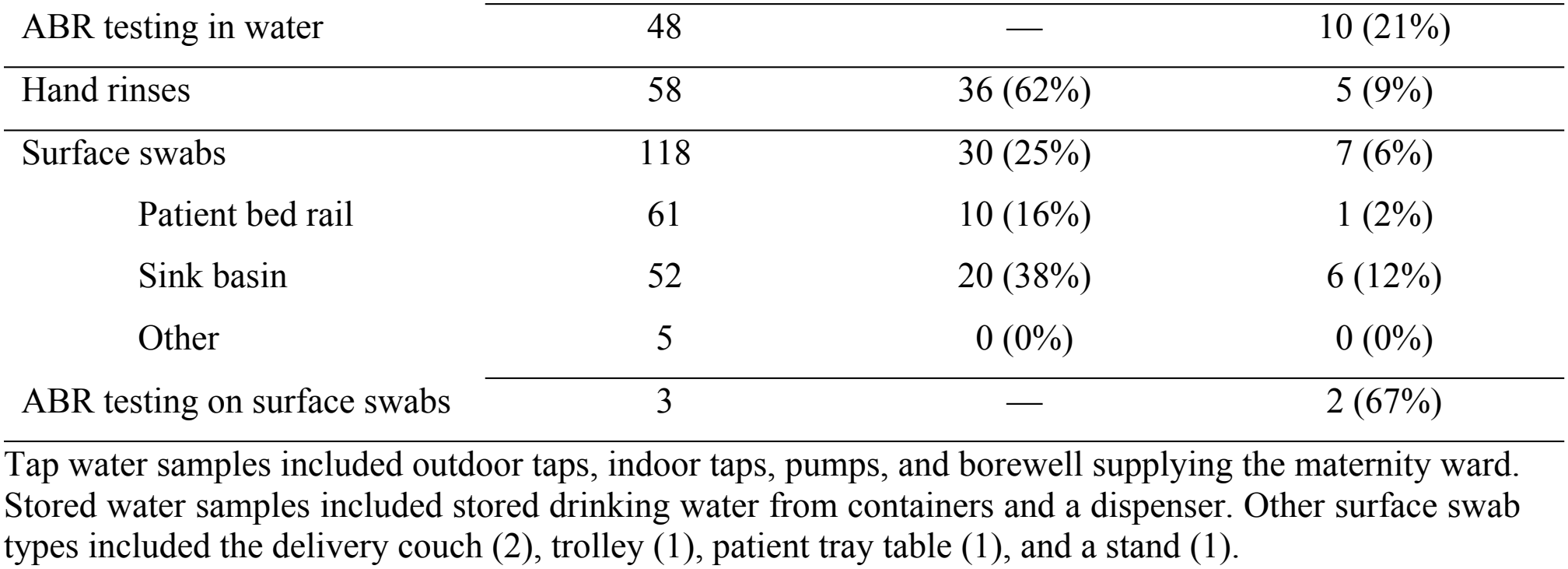
Number and proportion of sample types with total coliform, *E. coli*, and antibiotic resistance (ABR).

| **Sample type** | **Samples (N)** | **Total coliform n (%)** | ***E. coli* n (%)** |
|---|---|---|---|
| Water | 118 | 104 (88%) | 71 (60%) |
| Tap water | 85 | 81 (95%) | 57 (67%) |
| Stored water | 33 | 23 (70%) | 14 (42%) |
| ABR testing in water | 48 | — | 10 (21%) |
| Hand rinses | 58 | 36 (62%) | 5 (9%) |
| Surface swabs | 118 | 30 (25%) | 7 (6%) |
| Patient bed rail | 61 | 10 (16%) | 1 (2%) |
| Sink basin | 52 | 20 (38%) | 6 (12%) |
| Other | 5 | 0 (0%) | 0 (0%) |
| ABR testing on surface swabs | 3 | — | 2 (67%) |

Tap water samples included outdoor taps, indoor taps, pumps, and borewell supplying the maternity ward. Stored water samples included stored drinking water from containers and a dispenser. Other surface swab types included the delivery couch (2), trolley (1), patient tray table (1), and a stand (1).

*E. coli* was detected in water (60%), healthcare provider hands (9%), and high touch surface areas (6%) in maternity wards in facilities (Fig 3). Of the 48 water and 3 surface swab samples that were positive for *E. coli* and selected for antibiotic-resistant (ABR) bacteria test, 21% and 67% were positive for cefotaxime-resistant *E. coli*. The prevalence of bacterial contamination was highest in water (88% total coliform and 60% *E. coli*) (Table 2). Over half of hand rinses (62%) and 25% of high touch surface areas were positive for total coliform. The median most probable number (MPN) per 100 ml *E. coli* enumerated in water, surfaces, and hand rinse samples was 2 MPN/100mL (IQR: 0-17), 0 MPN/cm^2^ (IQR: 0-0), and 0 MPN/100mL (IQR: 0-0).

**Figure 3.**
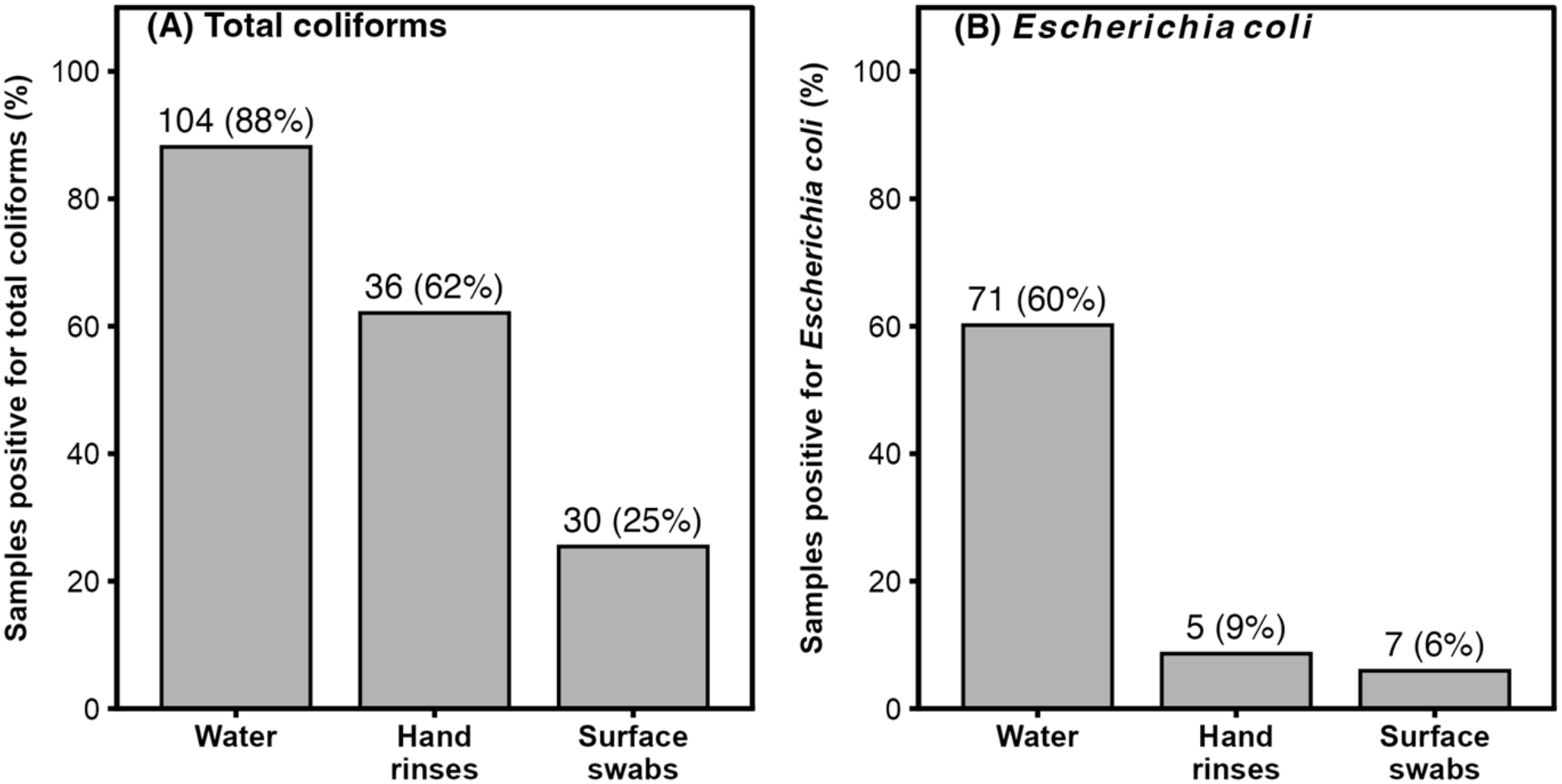
Total coliform and fecal contamination (*Escherichia coli*) in maternity wards. **(A)** Percent of samples positive for total coliforms and **(B)** percent of samples positive for *Escherichia coli* in water, hand rinse, and surface swab samples collected from maternity wards.

Several facility-based characteristics were associated with fecal contamination, with patterns varying by sample type (Fig 4). Among the water sample types, detecting fecal contamination in the maternity ward water supply was inversely associated with having an onsite water source (borewell) (PR = 0.73, 95% CI: 0.48–1.02), a dedicated IPC budget (PR = 0.67, 95% CI: 0.55–0.82), and performing vaginal deliveries only (PR = 0.64, 95% CI: 0.35–0.96). There was no association between detecting *E. coli* in the water supplied to the maternity ward and other facility-level characteristics (Fig 4 and S1 Table).

**Figure 4.**
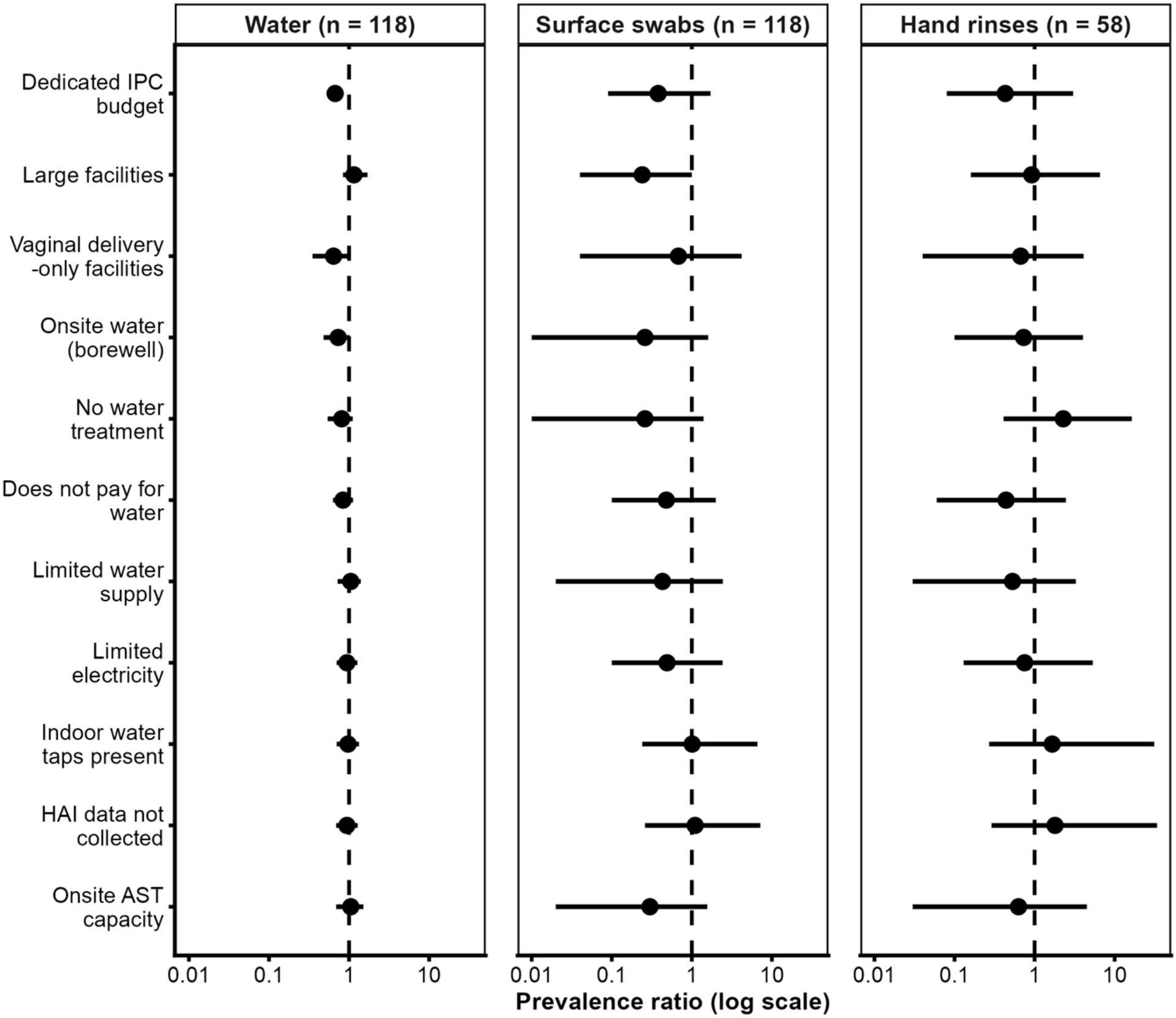
Associations between facility-based characteristics and *Escherichia coli* contamination across water, surface, and hand samples. Points indicate prevalence ratios (PRs), and horizontal lines indicate 95% confidence intervals, plotted on a logarithmic scale. The dashed vertical line represents the null (PR = 1). PRs compare the listed category with the reference category shown in S2 Table.

There was also an inverse association between facility size and fecal contamination on surfaces. Larger facilities serving ≥1,500 patients/month had a far lower prevalence of *E. coli* contamination on surfaces compared with smaller size facilities serving <1,500 patients per month (PR = 0.24, 95% CI: 0.04–1.00). No other facility level characteristic was associated with fecal contamination on surfaces (Fig 4).

There was no association between fecal contamination on health care provider hands and any of the facility level characteristics (Fig 4 and S1 Table).

## Discussion

This study reports the prevalence of fecal contamination in water supplies, healthcare provider hands, and surfaces in maternity wards across 60 healthcare facilities in western Kenya. The prevalence of environmental contamination with *E. coli* and cefotaxime-resistant *E. coli* was substantially higher in water samples than in hand-rinse and surface swab samples, suggesting that water may represent an important environmental reservoir of fecal bacteria within maternity wards. In contrast, healthcare provider hand rinse and surface swab samples may reflect the dynamic nature of environmental contamination within maternity wards of rural healthcare facilities. As a comparison with a non-healthcare setting, a global systematic review and meta-analysis of fecal indicators on hands found a mean *E. coli* prevalence of 62% (95% CI: 40%–82%) globally, and up to 69% (95% CI: 48%–88%) in LMICs [15]. This difference from our observed prevalence is likely partly attributed to cohort type; the systematic review identified studies in community or household settings, whereas our study monitored professional healthcare providers operating under institutional hand hygiene guidelines.

We identified several water-related pathways that could expose mothers and neonates to fecal contamination, including facility delivery rooms’ water conveyance methods. Nearly half of the surveyed facilities transport water from outdoor taps to store in delivery room containers. Among these facilities, 81% had *E. coli* contamination in their water supply. There was no association between reported water treatment and microbial water quality, suggesting inadequate treatment. Previous studies have found that fecal bacteria recontamination of water can occur during collection, transportation, or storage [18]. In a prior meta-analysis examining fecal indicator bacteria contamination in source and household stored drinking water in LMICs, the mean percentage of samples contaminated with fecal indicator bacteria increased from 46% (95% CI: 33, 60%) at the source water to 75% (95% CI: 64, 84%) in household stored water [18]. Similarly, water quality likely deteriorates between outdoor water collection points and delivery rooms within healthcare facilities, increasing maternal and neonatal exposure to fecal bacteria. If reported water shortages are due to intermittent utility water supply or seasonal variation, the risk of maternal and neonatal exposure to fecal bacteria may increase, contributing to HAIs [18–22]. Consistent with the importance of adequate water access in healthcare settings, Odoyo et al. [11] reported that availability of running water was associated with lower bacterial loads on high-touch surfaces in large Kenyan hospitals.

Consistent with these potential exposure pathways, the primary source of water was significantly associated with *E. coli* contamination in maternity ward water supplies, with a protective association for facilities that primarily relied on borewells compared with those that relied on piped utility supplies. Utility water supply is conveyed over long distances through intermittent distribution systems and is often stored for longer periods than borewell water, resulting in long residence times. These conditions may increase the risk of *E. coli* contamination through chlorine residual decay, biofilm formation and sloughing, backflow, intrusion via leaks, and the release of accumulated particles, potentially explaining the *E. coli* contamination observed in facilities that primarily relied on utility water supplies [19].

We also observed a significant association between the provision of cesarean section services and *E. coli* contamination in maternity ward water supplies, with facilities that reported conducting no cesarean deliveries in the previous month having 0.64 times the prevalence of *E. coli* contamination compared with facilities that reported conducting at least one cesarean delivery. Because larger facilities were more likely to conduct cesarean deliveries and to rely on utility water supplies, and because utility water supplies were associated with greater risk of detecting *E. coli* than borewell water supplies, this finding may reflect differences in maternity ward water supply infrastructure rather than the provision of cesarean delivery services itself, thereby, an important facility level risk to mothers and neonates [6].

Having a dedicated IPC budget was also associated with reduced prevalence of *E. coli* contamination in maternity ward water supplies. In Kenya, a facility IPC budget is intended to support procurement of IPC supplies, staff training, supervision and audits, surveillance activities, and WASH and environmental hygiene systems [23]. Facilities with a dedicated IPC budget may therefore have greater capacity to support routine IPC and WASH activities that maintain microbiologically safe water within maternity wards, including uninterrupted water supply and water treatment. Consistent with this hypothesis, 55% of facilities with a dedicated IPC budget reported treating their water, while only 30% reported water shortages. Consequently, maintaining a budget specifically for IPC activities may contribute to reducing maternal and neonatal exposure to fecal bacteria and the subsequent risk of HAIs associated with contaminated water.

Larger healthcare facility size was inversly associated with fecal contamination on maternity ward surfaces. Specifically, level 2 and 3 facilities had approximately four times the prevalence of fecal contamination on bedrails and sink drains compared with level 4 and 5. This finding may reflect limited resources for IPC in lower-level facilities. Previous studies identified sink drains as important reservoirs of ABR bacteria and potential source of patient transmission [9,24]. However, our findings differ from those of a study conducted in five Kenyan facilities which reported higher contamination with multidrug-resistant (MDR) ESKAPEE organisms on high touch surface areas in level 5 and 6 hospitals compared to smaller level 4 hospitals [8].

These findings should be interpreted within the broader context of IPC implementation across participating facilities. Although IPC guidelines were available in almost all facilities, challenges to IPC implementation persisted. For example, staff reported that implementation was constrained by disinfectant supply shortages, hand hygiene supply shortages, inadequate water availability, overcrowding, limited availability and capacity of facility laboratories to perform antibiotic susceptibility testing, and water quality testing, as well as inadequate data, including water quality data, to inform decision-making. This reflects broader evidence from SSA showing that, despite the adoption of national IPC policies and strategic plans, implementation at the facility level remains suboptimal [25]. Additionally, IPC program implementation in the region is constrained by inadequate financial resources, with fewer than 25% of countries reporting fully costed IPC budgets [25]. In our study, 23% of the facilities did not have an IPC budget, and 62% of facilities reported no annual water-related expenditures. Among the 38% of facilities that reported an annual water-related expenditure, water-related costs consumed a substantial proportion of the reported IPC budget, whereas comparatively fewer resources were allocated to hand hygiene and surface disinfection. Given the broad range of activities expected under a healthcare facility IPC program, these findings suggest that available financial resources are unlikely to adequately support IPC implementation [25] and may limit essential measures to prevent HAIs among mothers and newborns in maternity wards across rural public healthcare facilities.

A limitation of this study was the small number of healthcare facilities with positive hand rinse and surface samples, which limited statistical power and resulted in wide confidence intervals for several associations. Additionally, many healthcare facility characteristics were self-reported and may have been subject to reporting bias. However, direct environmental measurements and structured observations were used to complement key findings where possible. Finally, because this was a cross-sectional study, exposures and outcomes were measured at a single point in time, preventing the establishment of temporality; therefore, causality cannot be inferred.

## Conclusion

The findings from this study highlight multiple environmental pathways through which mothers and their neonates may be exposed to fecal contamination within maternity wards in rural, remote healthcare facilities. Maternity ward water supplies, bed rails and sink basins, and healthcare providers’ hands represent important environmental reservoirs of fecal contamination. Mother and neonate fecal exposure may be influenced by water source, allocated budget for IPC activities, and facility size. Interventions to reduce the risk of HAIs among mothers and neonates should prioritize providing low-cost, sustainable interventions to reduce fecal contamination in water supplies, thereby reducing exposure to bacterial pathogens such as *E. coli*.

## Data Availability

All data is included with the manuscript as supporting information.

## Acknowledgement

This work was funded by Coefficient Giving (previously Open Philanthropy), National Institute of Allergy and Infectious Diseases of the National Institutes of Health (R01AI184756), Global Innovation Fund, and the Stanford King Center on Global Development. We are grateful to all the participants and healthcare facilities that participated in this study for providing consent to collect valuable information and environmental samples. We extend our gratitude to the county governments of Kisumu, Busia, Siaya, and Migori for their support and approval to conduct this study. We also thank the Remit Kenya enumerators for their immeasurable contributions to data collection and sample processing. We would also like to thank Professor Ellen Eisen (Division of Environmental Health Sciences, University of California) for her contributions to the methodology and for providing guidance during the analysis and write up of this paper.

## Author Contributions

Conceptualization: Amy J. Pickering, Yoshika S. Crider, Joyce Kisiangani

Data curation: Joyce Kisiangani, Katie Connors

Formal analysis: Joyce Kisiangani, Katie Connors

Funding acquisition: Amy J. Pickering, Yoshika S. Crider

Investigation: Blastus Bwire, Mwanzia Kioko

Methodology: Yoshika S. Crider, Amy J. Pickering, Joyce Kisiangani, Katie Connors, Jeremy Lowe

Resources: Mwanzia Kioko, Blastus Bwire, Yoshika S. Crider, Jeremy Lowe

Supervision: Amy J. Pickering, Yoshika S. Crider, Blastus Bwire

Visualization: Joyce Kisiangani

Writing – original draft: Joyce Kisiangani

Writing – review & editing: Joyce Kisiangani, Katie Connors, Blastus Bwire, Mwanzia Kioko, Jeremy Lowe, Yoshika S. Crider, Amy J. Pickering

